# Gender-Affirming Care in Pediatric Chronic Pain Clinics: Current Practices and Perspectives Across Canada and the United States of America

**DOI:** 10.64898/2026.12.18.26370913

**Authors:** Annemarie Dedek, Christine T. Chambers, Jennifer Parker, Brittany Cormier, Katelynn E. Boerner, Emma Bondar, Simran Singh, Levi Du, Fiona Campbell, Amy Prescott, Jennifer Stinson, Lauren Harrison, Arati Mokashi, Jaris Swidrovich, Tim F. Oberlander, Rosheen Grady

## Abstract

Transgender and gender-diverse (TGD) youth experience disproportionately high rates of chronic pain and barriers to healthcare, yet little is known about healthcare professional (HCP) perspectives on delivering gender-affirming care within pediatric pain settings. We distributed an anonymous cross-sectional survey to HCPs in Canadian and U.S. pediatric chronic and transitional pain clinics via clinic emails and a pediatric pain listserv. The survey examined gender-affirming practices (e.g., asking about pronouns), perceived pain care needs of TGD youth, barriers and facilitators to care, and training needs. Quantitative data were summarized descriptively, and open-ended responses were analyzed using thematic analysis. A total of 113 HCPs participated, most commonly clinical psychologists (32.7%), nurses (24.8%), and physicians (23.9%). Nearly all respondents (97.3%) reported caring for TGD youth in their clinical practice, yet only 42.5% had reported receiving formal training in TGD healthcare, and nearly two-thirds (63.7%) indicated they would benefit from additional training. Reported gender-affirming practices varied across clinics. When asked whether TGD youth need different pain care or additional clinical considerations, 75 of 113 respondents (66.4%) answered yes. Respondents identified clinic- and system-level barriers, including limited time during visits, gaps in staff training, long waits for specialized services, and restrictive policies. Respondents identified education, interdisciplinary collaboration, inclusive clinical policies and documentation practices, and affirming clinical environments as key facilitators of gender-affirming care. These findings suggest that pediatric pain clinicians are routinely caring for TGD youth but continue to experience important gaps in training, clinical resources, and institutional support. Educational initiatives and system-level strategies that promote inclusive, interdisciplinary, and gender-affirming care may improve the delivery of equitable pediatric pain services for TGD youth.

**Summary:** Healthcare professionals in pediatric pain settings are increasingly caring for transgender and gender-diverse (TGD) youth, yet little is known about their perspectives on providing gender-affirming pain care. An online survey of 113 healthcare professionals from pediatric chronic and transitional pain clinics across Canada and the United States explored current clinical practices, perceived barriers and facilitators, and educational needs related to caring for TGD youth in pain clinics. Although nearly all respondents reported caring for TGD youth, implementation of gender-affirming practices varied, and approximately half had received TGD-specific education. Participants identified barriers at both clinic and healthcare systems levels, while emphasizing education, interdisciplinary collaboration, and inclusive clinical practices as key facilitators of affirming care. These findings highlight opportunities to strengthen professional education and institutional support to improve equitable, affirming pediatric pain care.

## Introduction

Transgender and gender diverse (TGD) youth are individuals whose gender identity and/or expression differs from societal expectations associated with their sex assigned at birth [45]. TGD youth experience significant health disparities and often face barriers to accessing healthcare, including stigma, discrimination, and limited professional knowledge regarding gender-affirming practices [36]. These challenges are particularly relevant in the context of chronic pain, which is increasingly understood through a biopsychosocial framework that incorporates biological, psychological, and social determinants of health [19,21]. Emerging evidence suggests that TGD youth may be at heightened risk for chronic pain due to the cumulative effects of minority stress, mental health burden, and systemic inequities in access to affirming care [3,8,28].

Chronic pain affects approximately one in five children and adolescents in the general population and can interfere with physical, psychological, social, and academic functioning [9]. In a clinical sample of 382 adolescents with chronic pain, sexual and gender minority youth reported greater pain interference, fatigue, sleep impairment, and mobility limitations than cisgender heterosexual peers, despite similar pain severity and duration [23]. Although estimates vary, between 1–4% of youth identify as transgender, with some studies suggesting higher proportions when gender diversity is assessed without restrictive terminology [1,4,13,26,27,41]. Recent work further suggests that gender-diverse youth with chronic pain may experience elevated pain-related difficulties and psychosocial distress, underscoring the need for equitable and responsive pain care approaches [8,28]. Despite this, there remains limited empirical data on how TGD youth are represented within pediatric pain care settings and how their needs are addressed in clinical practice.

Surveys of healthcare professionals (HCPs), primarily in adult settings, have examined knowledge, attitudes, and comfort across a range of clinical activities, from routine preventive care for TGD patients to prescribing gender-affirming hormones. Across these settings, HCPs frequently report limited formal training and low confidence in caring for TGD patients [6,10,16,20,25,31,39,43,44,46]. Fewer studies have examined pediatric practice. In a survey of pediatric anesthesiologists, 51% of those who answered the question (191 of 374) felt they had the knowledge to care for transgender patients [37]. The Canadian Pain Task Force has recommended training health professionals on sexual and gender diversity in pain care, using affirming language on patient intake forms, and normalizing the use of gender-inclusive pronouns in clinical care, research, and education [42]. Little is known about how pediatric pain teams put these recommendations into practice, including how clinicians ask about pronouns and seek permission to document a young person’s name and pronouns.

To inform clinician education and clinic practices, we surveyed HCPs in pediatric chronic and transitional pain clinics across Canada and the United States about how they provide gender-affirming pain care to TGD youth, the barriers and facilitators they encounter, and their training needs.

## Methods

### Study Design

This study employed a cross-sectional survey design to examine HCP perspectives on caring for TGD youth in pediatric pain settings. The survey was administered online using Qualtrics (Qualtrics LLC, Provo, UT, USA). Ethics approval for this study was obtained from the IWK REB (1030687) and University of Waterloo REB (47071). Participation was voluntary and anonymous. No identifying information was collected within the survey, and any contact information provided for the gift card draw was collected separately to ensure anonymity. Data were stored securely on password-protected institutional servers and accessed only by authorized members of the research team.

### Participants and Recruitment

Participants were HCPs providing care to youth (≤25 years of age) in chronic or transitional pain clinics in Canada or the United States. Eligible participants were required to be actively practicing in such settings and able to complete the survey in English. Participants from all healthcare disciplines represented within interdisciplinary pediatric pain clinics were eligible to participate.

We distributed the survey by email to pediatric chronic pain clinics identified through the online Pediatric Pain Clinic Directory [32] and through an international pediatric pain listserv hosted at Dalhousie University. Clinic administrators and listserv members were asked to forward the study invitation to eligible HCPs. We emailed the first group of clinics on February 4, 2025, and closed the survey in Qualtrics on June 9, 2025.

### Procedure

Participants accessed the survey via an online link and were first presented with an information and consent form outlining the study purpose, procedures, risks, and confidentiality protections. Eligibility screening questions were embedded within the consent process. Individuals who met eligibility criteria and provided informed consent proceeded to the survey.

The survey required approximately 25 minutes to complete, as determined in pilot testing. The consent form explained that participation was voluntary, that participants could stop before submitting the survey, and that their partial responses could still be used in the analysis. Upon completion, participants were given the option to enter a draw for one of four $50 CAD gift cards via a separate survey link to maintain anonymity.

### Survey

A multidisciplinary team with expertise in pediatric pain and gender-affirming care co-designed the *Gender in Pain Care Healthcare Professional Survey*. The team included pediatric pain clinicians, clinical psychologists, a pharmacist, anesthesiologists, pediatricians, nurses, researchers, a patient partner, and a community partner. These perspectives informed the selection of survey content relevant across pediatric pain settings. Gender-inclusive practices, such as asking patients how they wish to be addressed, can be used with patients of any gender. For the clinic environment item, the survey defined gender-affirming care as care that recognizes and supports a patient’s gender identity and expression (Table 3). The survey asked about respondents’ demographic and professional characteristics, the proportion of patients in their practice they believed identified as TGD, and clinical practices such as asking about pronouns and seeking permission to document patients’ names and pronouns. Open-ended questions explored perceived differences in pain care needs, barriers and facilitators to providing gender-affirming care, and areas for further training. The research team pilot-tested the survey before distribution.

### Patient and Community Partnership

This study was conducted in accordance with patient-oriented research principles. A lived experience consultant (patient partner) and a community partner contributed to survey development, interpretation of findings, and knowledge mobilization planning. Their involvement ensured that survey content was relevant to the experiences of TGD youth navigating healthcare systems.

### Data Analysis

Quantitative data were analyzed using IBM SPSS Statistics version 30.01.0 (IBM Corp., Armonk, NY, USA). We used thematic analysis to examine responses to the open-ended survey questions [5]. We treated responses as clinicians’ accounts of their practices and experiences and did not adopt a specific philosophical framework. EB and SS independently coded responses to each question. Coding was primarily inductive and semantic: they developed codes as they read, focusing on what clinicians explicitly described. During coding, the team recognized that clinicians’ descriptions of TGD youths’ pain care needs reflected biological, psychological, and social considerations. EB and SS met regularly with AD to discuss unclear responses and differing interpretations, agree on coding decisions, and develop and refine themes. The team selected anonymized quotations to illustrate each theme.

## Results

### Participant characteristics

A total of 113 HCPs participated in the survey. Participant demographic characteristics are presented in Table 1. Most respondents were assigned female at birth (82.3%) and identified as cisgender women (81.4%). Participants represented a broad age distribution, although the majority (84.1%) were between 31 and 60 years of age. Respondents were predominantly white (76.1%), with smaller proportions identifying as South Asian (6.2%), Mixed (5.3%), Latin American (3.5%), Middle Eastern (2.7%), Black (1.8%), East Asian (1.8%), or Southeast Asian (1.8%).

**Table 1.** Healthcare Provider Demographic Information.

|  |  | *n (=113)* | *%* |
|---|---|---|---|
| *Sex assigned at birth* | Female | 93 | 82.3 |
|  | Male | 19 | 16.8 |
|  | Prefer not to answer | 1 | 0.9 |
| *Gender Identity<sup>a</sup>* | Cisgender Woman | 92 | 81.4 |
|  | Cisgender Man | 20 | 17.7 |
|  | Not Listed | 1 | 0.9 |
| *Age (years)* | 21-30 | 8 | 7.1 |
|  | 31-40 | 36 | 31.9 |
|  | 41-50 | 30 | 26.5 |
|  | 51-60 | 29 | 25.7 |
|  | 61+ | 10 | 8.8 |
| *Race/Racial Background* <sup>b</sup> | Black | 2 | 1.8 |
|  | Latin American | 4 | 3.5 |
|  | White | 86 | 76.1 |
|  | Middle Eastern | 3 | 2.7 |
|  | Mixed | 6 | 5.3 |
|  | East Asian | 2 | 1.8 |
|  | South Asian | 7 | 6.2 |
|  | Southeast Asian | 2 | 1.8 |
|  | No Response | 1 | 0.9 |
| *Geographic Region - Canada* | Canada | 44 | 38.9 |
|  | Alberta | 14 | 12.0 |
|  | British Columbia | 3 | 2.6 |
|  | Nova Scotia | 5 | 4.3 |
|  | Ontario | 19 | 16.2 |
|  | Quebec | 2 | 1.7 |
|  | Saskatchewan | 2 | 1.7 |
| *Geographic Region – United States of America<sup>c</sup>* | United States of America | 68 | 60.2 |
|  | California | 17 | 14.5 |
|  | Colorado | 1 | 0.9 |
|  | Connecticut | 5 | 4.3 |
|  | Delaware | 4 | 3.4 |
|  | Georgia | 1 | 0.9 |
|  | Indiana | 1 | 0.9 |
|  | Iowa | 1 | 0.9 |
|  | Kansas | 3 | 2.6 |
|  | Maryland | 1 | 0.9 |
|  | Michigan | 6 | 5.1 |
|  | Minnesota | 3 | 2.6 |
|  | Missouri | 13 | 11.1 |
|  | North Dakota | 1 | 0.9 |
|  | Ohio | 2 | 1.7 |
|  | Pennsylvania | 2 | 1.7 |
|  | South Dakota | 1 | 0.9 |
|  | Tennessee | 3 | 2.6 |
|  | Texas | 5 | 4.3 |
|  | Wisconsin | 2 | 1.7 |
| *Geographic Region* | Prefer not to answer | 1 | 0.9 |

<sup>a</sup> The question and categories on gender identity used in the survey were taken directly from the Canadian Institute for Health Information Self-Identification Questionnaire frequently asked questions page with definitions for gender identity (2022)
<sup>b</sup> The question and categories are taken directly from the Canadian Institute for Health Information Guidance on the Use of Standards for Race-Based and Indigenous Identity Data Collection and Health Reporting in Canada (2022).
<sup>c</sup> Country percentages use all 113 respondents as the denominator. Respondents could report more than one practice location. Province and state percentages are based on 117 selections.

Participants represented pediatric pain clinics across both Canada (38.9%) and the United States (60.2%), spanning six Canadian provinces and 19 U.S. states. The most frequently reported practice locations were Ontario, California, Alberta, and Missouri (Table 1).

### Current gender-affirming practices in pediatric pain clinics

Clinical practice characteristics are summarized in Tables 2 and 3. Respondents represented a range of healthcare professions, most commonly clinical psychologists (32.7%), nurses (24.8%), physicians (23.9%), and physiotherapists (9.7%). Most respondents (70.8%) reported more than 10 years in practice, and the majority worked in urban clinical settings (84.1%). Respondents primarily provided care to child (1–12 years), adolescent (13–18 years), and young adult (19–25 years) populations.

**Table 2.** HCP Clinical Practice Demographic Information.

|  |  | *Participant n* | *Participant %* |
|---|---|---|---|
| *Currently in training?* | Yes | 3 | 2.7 |
|  | No | 109 | 96.5 |
|  | No answer | 1 | 0.9 |
| *Length of Time in Practice (years)* | 0 – 10 | 32 | 28.3 |
|  | 11 – 20 | 38 | 33.6 |
|  | 21 – 30 | 28 | 24.8 |
|  | 31 – 40 | 12 | 10.6 |
|  | 41+ | 2 | 1.8 |
|  | No Answer | 1 | 0.9 |
| *Practice in an Urban or Rural Setting?* | Urban | 95 | 84.1 |
|  | Rural | 2 | 1.8 |
|  | Both | 15 | 13.3 |
|  | No answer | 1 | 0.9 |
| *Age of Patients* | Infant (>1 year old) | 43 | 13.4 |
|  | Pediatric (1-12 years) | 104 | 32.5 |
|  | Adolescent (13-18 years) | 111 | 34.7 |
|  | Young adult (19-25 years) | 61 | 19.1 |
|  | No answer | 1 | 0.3 |
| *Profession* | Clinical Psychologist | 37 | 32.7 |
|  | Nurse<sup>*</sup> | 28 | 24.8 |
|  | Pharmacist | 1 | 0.9 |
|  | Physician<sup>†</sup> | 27 | 23.9 |
|  | Physiotherapist | 11 | 9.7 |
|  | Social worker | 4 | 3.5 |
|  | Other (please specify)<sup>‡</sup> | 4 | 3.5 |
|  | No answer | 1 | 0.9 |
| *Do you see TGD patients in your practice?* | Yes | 110 | 97.3 |
|  | No | 2 | 1.8 |
|  | No answer | 1 | 0.9 |
| *How many new TGD patients seen this past year?* | 0-10 | 50 | 44.2 |
|  | 11-20 | 15 | 13.3 |
|  | 21-30 | 16 | 14.2 |
|  | 31-40 | 3 | 2.7 |
|  | 41+ | 9 | 8.0 |
|  | No answer | 19 | 16.8 |
|  | Unknown | 1 | 0.9 |

<sup>\*</sup> Nurse category was compiled from Registered Nurse and Advanced Practice Nurse
<sup>†</sup> Physician category was compiled from multiple physician categories (e.g. Physical Medicine and Rehabilitation, Pediatrician, Neurologist, Anesthesiologist)
<sup>‡</sup> Write-in responses identifying a physician or nursing role were included in the corresponding profession category. Other professions included music therapy (n = 2) and recreational therapy (n = 2).

Of 113 respondents, 110 (97.3%) reported caring for TGD youth, two (1.8%) answered no, and one (0.9%) did not answer. Both respondents who answered no remained in the study. When asked whether their clinic provided a gender-affirming environment, 77 respondents (68.1%) answered “yes” and 20 (17.7%) answered “sometimes.” Fifty-eight respondents (51.3%) reported that their clinic’s intake form asked about pronouns. Sixty-two (54.9%) reported asking whether patients’ names and pronouns could be added to their documentation (Table 3). Responses suggested that implementation of specific gender-affirming clinical practices was variable across clinics. Similarly, 58.4% reported documenting when caregivers were not supportive of a patient’s gender identity or pronoun use.

**Table 3.** Gender-affirming Care Practices in the Chronic or Transitional Pain Clinic.

|  |  | *Participant n* | *Participant %* |
|---|---|---|---|
| *Do you feel that your clinic provides a gender-affirming care environment?* <sup>\*</sup> | Yes | 77 | 68.1 |
|  | No | 1 | 0.9 |
|  | Sometimes | 20 | 17.7 |
|  | No answer | 15 | 13.3 |
| *Do you wear a nametag or badge with your pronouns?* | Yes | 32 | 28.3 |
|  | No | 66 | 58.4 |
|  | Not applicable | 15 | 13.3 |
| *Does your clinic’s intake form ask about pronouns?* | Yes | 58 | 51.3 |
|  | No | 26 | 23.0 |
|  | Not sure | 13 | 11.5 |
|  | No answer | 16 | 14.2 |
| *When meeting patients face-to-face, do you ask about pronouns?* | Always | 33 | 29.2 |
|  | Sometimes | 56 | 49.6 |
|  | Never | 6 | 5.3 |
|  | No answer | 18 | 15.9 |
| *Do you ask if patients’ names and pronouns can be added to documentation?* | Yes | 62 | 54.9 |
|  | No | 15 | 13.3 |
|  | Other | 14 | 12.4 |
|  | No answer | 22 | 19.5 |
| *Do you document if caregivers are not supportive of the patient’s gender identity or use of pronouns?* | Yes | 66 | 58.4 |
|  | No | 25 | 22.1 |
|  | No answer | 22 | 19.5 |

<sup>\*</sup>Definition included in the survey: *Gender-affirming care can be understood as the processes through which a health care system cares for and supports an individual, while recognizing and acknowledging their gender identity and expression. The goal for gender-affirming care is gender affirmation, where a person can thrive as their authentic self. We are not asking whether the clinic is providing gender-affirming medical treatment (e.g. hormones, blockers, surgery).*

Direct discussions regarding pronouns during clinical encounters appeared less consistent. Fewer than one-third of respondents (29.2%) reported always asking patients about their pronouns, while approximately half (49.6%) reported doing so only sometimes, and 5.3% reported never asking. When asked whether they wore a nametag or badge with their pronouns, 32 respondents (28.3%) answered yes, 66 (58.4%) answered no, and 15 (13.3%) selected “not applicable.” Collectively, these findings suggest that while many pediatric pain clinics have incorporated elements of gender-affirming practice, the routine implementation of these practices remains inconsistent across professionals and clinical settings.

### Healthcare professional perspectives on the care needs of TGD youth

When asked whether TGD youth require different pain care or additional clinical considerations, 75 respondents (66.4%) answered yes, 23 (20.4%) answered no, and 15 (13.3%) did not respond. We identified four categories in respondents’ written explanations (Table 4). Respondents described how a young person’s medical history, including hormone therapy or surgery, could inform pain assessment. They also identified gender-affirming practices such as chest binding (compressing chest tissue to create a flatter appearance) or tucking (repositioning the external genitals to create a flatter contour under clothing) as potential contributors to pain that clinicians could explore with a patient. Other explanations focused on the circumstances in which a young person experienced pain. One respondent listed “trauma, poverty, gender dysphoria” (HCP #29) together as examples of individual experiences that could influence the approach to care. Another explicitly linked the experience of being minoritized to a young person’s “overall stress response and pain presentation” (HCP #16). These accounts illustrate why respondents considered both individual experiences and the social conditions surrounding them relevant to understanding a patient’s pain.

**Table 4.** HCP Perspectives on whether Transgender and Gender-diverse Pain Patients Require Different Care or Clinical Considerations.

| *Clinical Consideration* | *What Respondents Described* | *Representative Quotation* |
|---|---|---|
| *Medical history and gender-affirming practices* | Respondents considered hormone use and surgical history relevant to pain assessment and identified practices such as chest binding or genital tucking as potential contributors to pain | “Transgender and gender-diverse pain patients need clinical care that considers hormonal treatments, surgeries…” – HCP #7 |
| *Psychological and emotional experiences* | HCPs described how dysphoria, trauma, anxiety, and other individual stressors could shape a young person’s pain experience and coping | “Each patient has specific needs that impact the care approach, e.g. trauma, poverty, gender dysphoria, [or] eating disorder. We should be equipped to address their pain care and assess [the] impact of stressors on pain...” – HCP #29 |
| *Social and structural conditions* | HCPs linked stigma, discrimination, access to care, and the availability of support to the circumstances in which youth experience and manage pain | “I think being minoritized by gender identity plays a role in these patients' overall stress response and pain presentation.” – HCP #16 |
| *Gender affirmation in routine pain care* | HCPs described using patients’ names and pronouns, creating an affirming environment, and considering gender-related factors during pain assessment | “...there needs to be additional clinical considerations from a gender affirming care standpoint (e.g. using pronouns/name, environment/staff that are gender affirming, knowledge about gender affirming medications/equipment that could contribute to pain) ...” – HCP #18 |

Respondents also described how they would incorporate these considerations into a routine pain visit. One clinician discussed using the patient’s name and pronouns, ensuring that staff and the clinic environment were affirming, and having “knowledge about gender affirming medications/equipment that could contribute to pain” (HCP #18). In this account, providing affirming care shaped both how the team interacted with the young person and which possible contributors to pain it considered during assessment.

### Perceived barriers and facilitators to providing gender-affirming pediatric pain care

HCPs were asked about barriers within the healthcare system, barriers in their own practice, and factors that facilitated gender-affirming pain care. At the healthcare system level, respondents identified staffing shortages, limited access to specialized services, gaps in professional education, and policies governing access to gender-affirming treatment (Table 5). One clinician described how delays in accessing specialized services affected the care available through their own clinic: “Wait times for pediatric gender affirming care clinics are astronomical which greatly impacts the amount of benefit the patient can receive from our pain clinic” (HCP #40).

**Table 5.** HCP-reported Healthcare System-level Barriers to Providing Gender-affirming Pediatric Pain Care.

| *Theme* | *Theme Description* | *Representative Quotation* |
|---|---|---|
| *Social* | Social (e.g. bias, discrimination), familial, and/or cultural factors that act as barriers | "Parents at times are a barrier due to not accepting or patient does not feel comfortable telling parents due to their political or religious views" – HCP #25 |
| *Structural/administrative* | How services are staffed and organized can limit access to affirming care, including timely access to specialist support | "Generally, we are understaffed across the board to provide physical, mental, and pharmaceutical supports for this population. Wait times for pediatric gender affirming care clinics are astronomical which greatly impacts the amount of benefit the patient can receive from our pain clinic." – HCP #40 |
| *Education/training* | Lack of education and/or training of HCP's and staff on TGD care | "Lack of Provider Training: no specialized training in transgender health and gender-affirming care.” – HCP #39 |
| *Political* | Political stances on TGD of HCP's and/or patients’ families, restrictive government laws | "Political barriers (at the federal and state level) that govern under what context and how, if any, gender-affirming care is 'permitted.” – HCP #58 |

Within their own clinics, respondents described how the structure of an appointment could limit opportunities to explore a young person’s pain experience (Table 6). One clinician explained that the psychology portion of an interdisciplinary intake could be too brief to discuss how gender identity and pain intersected for an individual patient. In those circumstances, they sometimes recommended a separate, more detailed psychology assessment. Another clinician described a challenge during treatment planning. In their experience, young people sometimes understood their pain as separate from their gender identity, and recommendations such as reducing chest binding time “may not be aligned with their desired practices” (HCP #4).

**Table 6.**
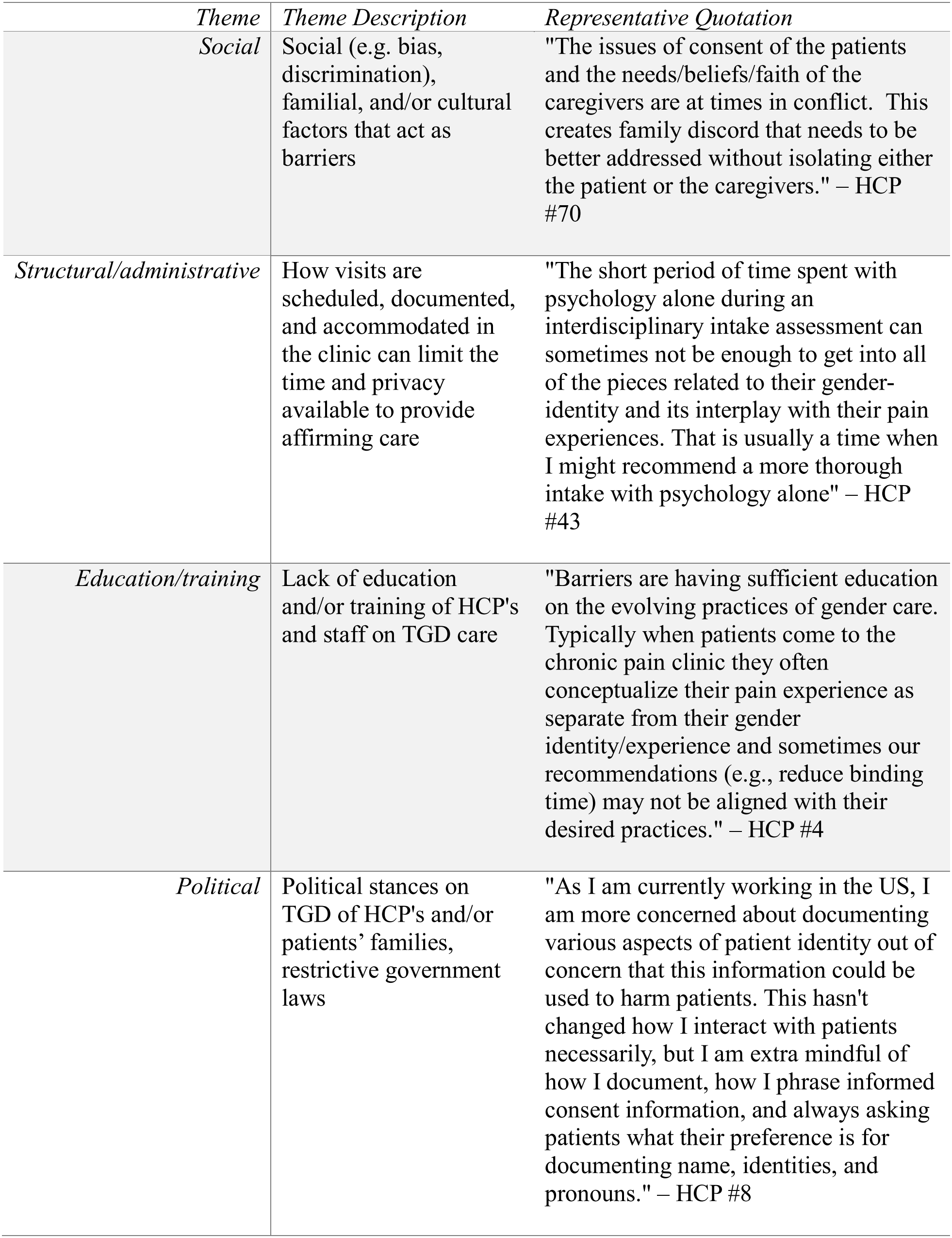
HCP-reported Practice-level Barriers to Providing Gender-affirming Pediatric Pain Care.

Documentation illustrated how the same aspect of clinical practice could present a barrier or facilitate care. One US clinician was concerned that recording aspects of a patient’s identity could put them at risk. This concern shaped how the clinician discussed consent and what they entered in the chart. They described “always asking patients what their preference is for documenting name, identities, and pronouns” (HCP #8, Table 6). Another respondent identified their hospital’s electronic documentation capabilities and provision of pronoun badges as practical supports for affirming care (HCP #95, Table 7). Respondents also identified educational resources as facilitators. One clinician valued TransCareBC [35] as a resource for families and providers and identified a gap particularly relevant to pain clinicians, observing that much of the available training focused on gender-affirming medical treatments, with less guidance on “delivering other forms of care in an affirming way” (HCP #74, Table 7).

**Table 7.** HCP-reported Facilitators of Gender-affirming Pediatric Pain Care.

| *Theme* | *Theme Description* | *Representative Quotation* |
|---|---|---|
| *Support Staff* | Psychologists, social workers, nurse practitioners, colleagues, etc. | "We work closely with the gender pathways team that has a pediatrician, endocrinologist, and social workers on our patient care." – HCP #4 |
| *Structural/administrative* | Specialized services, gender care clinics, physical environment, documentation/charting | "yes, robust documentation capabilities in EMR and hospital provides badges with pronouns.” – HCP #95 |
| *Education/training* | Education and training on TGD patients for HCPs and staff | "TransCareBC is a great resource aiming to support families as well as educate providers, though the majority of provider training and support is focused on delivering gender affirming medical treatments, not delivering other forms of care in an affirming way" – HCP #74 |

Many respondents highlighted the value of interdisciplinary collaboration, noting that pediatric pain teams composed of professionals from diverse clinical backgrounds are well positioned to address the biological, psychological, and social factors that contribute to pain while tailoring care to each young person’s needs. One respondent described partnering with colleagues who had expertise in gender-affirming care within the same hospital. They explained, “We’ve also worked as a team to increase education and tailor services based on needs” (HCP #81). Participants further emphasized that fostering welcoming and affirming clinical environments, including the routine use of inclusive language, visible indicators of allyship, and respectful communication, can improve patient comfort, trust, and engagement with care. Collectively, these findings suggest that many of the barriers identified by HCPs may be addressed through interventions operating at both the clinic and health systems levels (e.g., addressing staffing shortages and long waits for specialized gender-affirming services), with education, interdisciplinary collaboration, and inclusive clinical environments viewed as key components of high-quality gender-affirming pediatric pain care.

### Training needs

Of 113 participants, 48 (42.5%) reported receiving general education on caring for TGD people during their professional training or continuing education, 38 (33.6%) reported no such education, and 27 (23.9%) did not answer. When asked whether they would benefit from training or additional training in caring for TGD patients, 72 participants (63.7%) answered yes, 14 (12.4%) answered no, and 27 (23.9%) did not answer. Of the 72 participants who expressed interest in further training, 71 responded to an open-ended question that provided examples of possible topics (Table 8). Respondents described wanting guidance on how to discuss gender identity directly and sensitively, assess pain related to gender-affirming care and practices, and navigate ethical questions about caregiver involvement. Their responses also reflected uncertainty about how to support patients when circumstances changed beyond the pain clinic. One clinician, for example, wanted help anticipating how to care for youth whose access to gender-affirming treatment might be interrupted.

**Table 8.** HCP-requested Areas for Further Training Related to Pain Care in the TGD Youth Population.

| *Theme* | *Theme Description* | *Representative Quotation* |
|---|---|---|
| *Related pain* | Pain related to gender affirming care and practices | "I enjoy working with this population SO much and feel I have developed great rapport and success with these patients. I am always looking to learn and grow and would love more training in pain related gender-affirming care and practices…" – HCP #14 |
| *Political* | Supporting TGD patients in a changing political landscape | "…how to navigate changes when certain treatments in this realm are suddenly stopped (I have not seen this yet, but it is very close on the horizon)." – HCP #31 |
| *Inclusivity* | Making healthcare environment/documentation more inclusive | “...working with hospital administration to make clinic and waiting rooms more inclusive spaces – I feel as though I know ways that would help with this, but need support in how to bring these concerns to administration in order for changes to occur.” – HCP #18 |
| *Advocacy/Resources* | Health professional advocacy for patients, TGD-related resources | “Supporting TGD patients with exploring their identity (what is within the scope of psychology and what should be referred to peer support/TGD resources).” – HCP #57 |
| *Assessing gender identity* | Assessing gender identity | “How to assess gender identity (particularly communication that is straightforward, sensitive, but not apologetic).” – HCP #90 |
| *Ethics* | Navigating ethical issues associated with TGD identity | “How to navigate ethical issues related to caring for TGD patients (particularly on parental involvement o[r] lack of involvement).” – HCP #91 |

Respondents also described situations in which they knew what they hoped to accomplish and wanted guidance on how to proceed. One clinician sought clarity about their role in supporting youth who were exploring their gender identity, including “what is within the scope of psychology and what should be referred to peer support/TGD resources” (HCP #57). Another had identified ways to make clinic and waiting rooms more inclusive and wanted “support in how to bring these concerns to administration in order for changes to occur” (HCP #18). These examples illustrate what training in advocacy and inclusion could address in practice, from deciding when to connect a young person with peer support to involving hospital leadership in changes to the clinic environment.

## Discussion

This study provides one of the first descriptions of HCP perspectives on gender-affirming care within pediatric chronic pain settings. Nearly all respondents reported caring for TGD youth in their clinical practice, highlighting that gender diversity is now a routine consideration within pediatric pain care rather than a niche or infrequent clinical scenario. Many respondents perceived their clinic environment as gender affirming. When asked specifically about face-to-face encounters, 29.2% reported always asking patients about their pronouns and 49.6% reported sometimes doing so. The meaning of that variation depends in part on the circumstances of the encounter. In interviews with gender-diverse youth living with chronic pain, participants valued clinicians’ use of their names and pronouns and expressed different preferences about whether and when to be asked [2]. In interviews with six autistic and gender-diverse youth with chronic pain, participants described how clinicians’ dismissal of their gender identity undermined trust in the pain care team, and one recounted avoiding medical visits after being repeatedly misgendered [11]. A young person may also be reluctant to disclose their gender identity in the presence of a caregiver [40]. Our survey captured how often clinicians asked about pronouns. Understanding how youth experienced those conversations would also require knowing who was present and how clinicians responded to each young person’s preferences. HCPs identified barriers operating at both healthcare system and clinic levels, described practical facilitators that support affirming care, and expressed a clear desire for additional education. Collectively, these findings suggest that although pediatric pain clinicians recognize the importance of gender-affirming care, opportunities remain to improve consistency, confidence, and institutional support across clinical settings.

### Meeting an evolving clinical need

One of the most notable findings from this study is the high proportion of HCPs who reported caring for TGD youth. Although estimates vary, the number of youths identifying as TGD has increased in recent years, likely reflecting greater societal awareness, increased visibility, and improved recognition of gender diversity [1,4,26,27]. As a result, pediatric pain clinics are increasingly providing care for TGD youth, creating a growing need for clinicians to feel prepared to provide equitable, affirming care [2,3,38]. Importantly, exposure appears to have outpaced formal education. Nearly all respondents reported caring for TGD youth, yet only 48 respondants had received TGD-specific education during their professional training, and almost two-thirds indicated they would benefit from additional education. This discrepancy suggests that many clinicians are acquiring knowledge through clinical experience rather than structured educational opportunities. Similar findings have been reported across other pediatric and adult healthcare settings, where professionals frequently recognize the importance of gender-affirming care while simultaneously reporting limited formal training and reduced confidence in their clinical knowledge [6,7,37]. Together, these findings reinforce the need for educational initiatives that reflect the realities of contemporary pediatric practice. Importantly, however, many respondents also perceived that their clinics already fostered gender-affirming environments. This suggests that pediatric pain services may have an existing foundation upon which additional education, standardized clinical practices, and system-level improvements can be built. Rather than creating entirely new models of care, efforts may be most effective when they strengthen and standardize practices that many clinics have already begun to implement.

### Gender-affirming pain care extends beyond inclusive language

Although visible indicators of inclusion, such as asking about pronouns or documenting affirmed names, are important components of respectful care [3,15,24], respondents consistently described gender-affirming pain care as extending beyond communication practices alone. When asked whether TGD youth require different pain care or clinical considerations, respondents highlighted biological, psychological, and social factors that align closely with a biopsychosocial understanding of chronic pain. Participants emphasized the importance of understanding gender-affirming medical care, including hormone therapy, chest binding, genital tucking, and gender-affirming surgeries, and considering how these factors may influence pain assessment or management. Equally important were psychological considerations, including the impact of gender dysphoria, anxiety, trauma, and minority stress, as well as social influences such as discrimination, stigma, and access to affirming healthcare. Rather than suggesting that pain itself can differ fundamentally in TGD youth, respondents described the importance of integrating these contextual factors into comprehensive pain assessment and management. These findings reinforce that gender-affirming care should not be conceptualized as a separate model of pain care, but rather as high-quality, patient-centered care that takes into account each young person’s experiences and circumstances.

### Barriers, facilitators, and opportunities for implementation

HCPs identified barriers operating at multiple levels of the healthcare system. At the healthcare system level, respondents described structural challenges including limited access to gender-affirming services, insufficient educational opportunities, institutional and policy barriers, and broader societal stigma and discrimination. Within individual clinics, respondents highlighted practical challenges including inconsistent documentation systems, uncertainty regarding appropriate terminology and communication, limited institutional support, and insufficient opportunities for continuing education. Interestingly, many of the facilitators identified by respondents directly addressed these barriers. Increased access to education and practical training was consistently identified as a means of improving professional confidence, while standardized documentation practices, inclusive institutional policies, and access to gender-affirming resources were viewed as opportunities to improve consistency in care. Respondents also emphasized the importance of interdisciplinary collaboration, recognizing that pediatric pain teams are uniquely positioned to address the biological, psychological, and social factors contributing to pain while drawing on complementary expertise from multiple disciplines. Institutional support and the actions of individual clinicians each have a place in affirming pain care. In a cross-sectional study of transgender and nonbinary youth, acceptance of their gender identity by at least one adult was associated with lower odds of reporting a suicide attempt in the previous year. Acceptance from healthcare professionals was also associated with lower odds of this outcome [34]. Within a pain visit, an individual clinician can communicate that acceptance by asking how a young person wishes to be addressed and with whom that information can be shared. Clinic policies and documentation systems can help the rest of the team honour those preferences across visits.

### Considering the broader healthcare environment

In the United States, restrictions on gender-affirming medical care for minors and threats directed at clinicians and institutions have disrupted services and contributed to clinic closures [14,29]. When survey recruitment began in February 2025, 26 U.S. states had laws restricting youth access to gender-affirming care [17]. By November 2026, 28 states had enacted such laws or policies [18]. Our respondents described how this broader environment entered the pain consultation itself. When asked what helped their team provide gender-affirming care, one respondent reported that a source of support was no longer available at their hospital because of legislation. Gzesh and colleagues have proposed that clinicians who provide gender-affirming care to youth may experience moral distress when laws or institutional policies prevent them from providing care they believe their patients need [22]. Pediatric pain clinicians may face similar tensions when services their patients rely on become unavailable. One US clinician explained that concern about how information in the medical record might be used to harm patients shaped how they discussed consent and asked patients what they wanted documented about their name, gender identity, and pronouns. Another respondent wanted guidance on how to support patients if a gender-affirming treatment suddenly became unavailable, a possibility they anticipated but had yet to encounter in their practice. These accounts identify practical questions for pediatric pain teams: how to respect a young person’s preferences about documentation and how to support continuity of pain care when access to another service is uncertain.

### Limitations

Several limitations should be considered when interpreting these findings. First, this cross-sectional survey reflects HCP perceptions at a single point in time and therefore cannot capture changes in clinical practice or attitudes over time [30]. Furthermore, responses were self-reported and are inherently susceptible to sources of survey response bias, including recall bias and social desirability bias [12], particularly given the increasing emphasis on equity, diversity, and inclusion within healthcare. A notable limitation relates to survey completion. Although 113 HCPs participated, 27 respondents did not complete the entire survey. Notably, more than half of these respondents (14 of 27) discontinued immediately after the first TGD-specific question, which asked whether they cared for TGD youth in their clinical practice. Although the reasons for discontinuation are unknown, this pattern may indicate that HCPs who were less comfortable discussing gender diversity, less engaged with the topic, or less likely to provide gender-affirming care were underrepresented in the final sample. Consequently, the findings may overestimate the prevalence of affirming practices or willingness to engage in additional education. At the same time, this pattern may itself reflect the broader healthcare climate surrounding gender diversity and highlights the challenges associated with conducting research in this area.

Additional limitations include the predominance of respondents identifying as white and practicing in Canada and the United States of America. As experiences of gender diversity and access to affirming healthcare vary across cultural, racial, sociopolitical, and healthcare system contexts, these findings may not be transferable to more diverse populations or healthcare settings [15,33]. Furthermore, although this study provides important insight into HCP perspectives, it does not capture the experiences of TGD youth themselves. Future work integrating patient, family, and professional perspectives will be important for understanding how gender-affirming practices influence care experiences and clinical outcomes within pediatric pain settings.

## Conclusions

Gender-affirming care is becoming an increasingly relevant component of pediatric chronic pain practice as more clinics provide care to TGD youth. Although HCPs recognize the importance of affirming care and identified numerous practical strategies to support its delivery, considerable variability remains in current clinical practices, professional education, and institutional support. The findings of this study suggest that improving gender-affirming pediatric pain care will require coordinated efforts that extend beyond individual clinicians to include educational initiatives, interdisciplinary collaboration, inclusive clinical infrastructure, and organizational commitment. TGD youth should help set priorities for pediatric pain services and work with clinical teams to design and evaluate changes to care.

## Data Availability

All data produced in the present study are available upon reasonable request to the authors

